# Blocking Sensory Nerve Conduction in the Human Thumb Using High Frequency Alternating Current (HFAC) Electrical Stimulation

**DOI:** 10.64898/2026.12.10.26370135

**Authors:** Todd J. Hullfish, Rachel Tam, Quinn Tate, Josh R. Baxter

**Author notes:** **Corresponding Author.** Josh R Baxter.

## Abstract

Chronic pain is a leading contributor to disability and decreased quality of life globally. Osteoarthritis (OA) of the thumb carpometacarpal (CMC) joint is particularly painful and disabling for many older people. High Frequency Alternating Current (HFAC) electrical stimulation can rapidly and reversibly block nerve conduction, but evidence for its clinical utility is limited. We recruited 21 healthy young adults to test the effectiveness of HFAC for blocking cutaneous sensation in the thenar eminence. We delivered HFAC to the median nerve transcutaneously at 3, 5, 8, and 10 kHz in symmetric, biphasic square waves through a constant current stimulator. We tested Mechanical Detection Threshold (MDT) using von Frey monofilaments and key pinch strength before, during, and after stimulation. All stimulation frequencies significantly increased MDT compared to pre- and post-stimulation levels (p < 0.0001), with 5 kHz producing the largest mean difference (5.67 g). Key pinch strength decreased slightly during stimulation (∼5%, p = 0.023) but did not differ between frequencies (p ≥ 0.926). Our study supports the feasibility of transcutaneous HFAC sensory block in healthy adults, though its clinical utility in CMC OA remains to be tested. Our results showing increased MDT are consistent with HFAC rather than gate-control effects. Future work will test HFAC in patients with CMC OA to determine its ability to decrease pain, preserve motor nerve conduction, and improve function.

**New & Noteworthy:** High Frequency Alternating Current electrical stimulation is an emerging tool and our study add support to the preclinical data and our hypothesis, that it is selective, immediate, and reversible block of nerve conduction in humans. Our HFAC paradigm is delivered transcutaneously, meaning it can be done safely and non-invasively in a wide array of patients. The wide range of effective blocking frequencies in the wrist is encouraging, as it means that the stimulation frequency can be tuned to target nerves at many different joints effectively.

## Introduction

Chronic pain is a leading contributor to disability and decreased quality of life for people globally. (1) Chronic pain is classified clinically as pain that has lasted 3-6 months after an inciting event like injury. However, chronic pain is often not associated with an ongoing injury or pathologic process, making it difficult to treat. Patients in a chronic pain state have a wide array of complex changes to the peripheral and central nervous system that are thought to be driven by constant and increasing exposure to noxious stimuli resulting from concurrent conditions like osteoarthritis (OA). (2,3) The progressive degradation of articular cartilage in joints due to OA is thought to lead to increased bone-on-bone contact during activities of daily living. However, the radiographic severity of OA does not correlate with the severity of pain, suggesting that the source of pain is not strictly physiologic. (4)

OA of the thumb carpometacarpal (CMC) joint is a particularly painful and disabling condition, as many activities of daily living and self-care rely heavily on the prehensile function of the thumb. (5–12) Most treatments for CMC OA are focused on reducing pain for patients, with bracing being an effective intervention in early-stage OA. (13) In later stages, however, the pain becomes so severe that surgical options are taken. While many surgical techniques treat CMC OA, these options provide limited benefit. (14–16) Additionally, while most of the available surgical techniques are effective at relieving pain, they require prolonged recovery time and reduce the function of the thumb (17,18), increasing disability for patients. Recently, CMC joint denervation has received increased attention as a strategy to reduce pain without altering structure and to shorten recovery times. (19) This technique resects the pain sensory nerve endings by targeting nerve structures that innervate the thumb CMC joint including the radial nerve, thenar motor branch of median nerve, palmar cutaneous branch of median nerve, and lateral antebrachial cutaneous nerve. However, clinical screening tools are lacking to determine which patients would benefit the most from this denervation technique.

Electrical stimulation has been a popular tool for modifying nervous system function for several centuries. (20) Today, electrical stimulation is used as both a diagnostic and therapeutic tool for myriad medical conditions. High Frequency Alternating Current (HFAC) electrical stimulation blocks action potentials by delivering kilohertz frequency pulse trains to the nerve. (21) HFAC nerve blocks generate an electric field with alternating polarity to shift the cell membrane resting potential causing sustained depolarization that inactivates voltage-gated sodium channels, preventing the opening of voltage-gated ion channels, and preventing axons from transmitting action potentials along the length of the targeted nerve. (22) The block onset is near instantaneous, (21) and the nerve function returns to normal within 500ms after stimulation is ceased for brief stimulation sessions but may be prolonged after lengthy stimulation sessions. (21) This is an important quality of HFAC nerve blocks for evaluating nerve contributions to motor and sensory function as well as potential therapeutic use for short-term pain management during pain evoking tasks. When stimulating nerves, electrical stimulation can result in onset firing that limits the clinical utility of electrical stimulation. However, the ramping of stimulation amplitude has been shown to mitigate onset response for motor nerves. (23) Additionally, the alternating polarity of the electrical current delivered and the small pulse widths necessary to stimulate in the kilohertz frequency range make HFAC safe, as the small amount of total charge delivered during any given active stimulation is charge neutral, and small animal experiments have demonstrated that stimulation does not damage the target axon bodies. (24) The mechanism of electrical nerve blocks has been demonstrated several times in both small animal (21,22,25–27) and computer models. (22) However, HFAC electrical stimulation lacks *in vivo* evidence in human subjects, and more work is needed to establish stimulation parameters that most effectively induce an electrical nerve block in clinical settings.

Human subject experiments have established the feasibility of delivering HFAC stimulation to apply targeted knockdown of either sensation or motor function. Recent work by Avendaño-Coy et al. demonstrated that 5kHz HFAC may be effective at reducing sensation in the upper limb comparably to transcutaneous electrical nerve stimulation (TENS). (28) Serrano-Muñoz et al. demonstrated that 20kHz HFAC can suppress motor function without affecting sensation. (29) However, these studies mimicked experiments that used TENS, limiting their utility as evidence as an electrical nerve block. Electrode placement and stimulation duration followed TENS conventions, meaning that gate-control (30) effects likely contributed to the reductions in sensation observed, as the spinal cord adapted to the constant sensory input from the stimulation. (31) Thus, there is still a need to demonstrate the ability to deliver an electrical nerve block via HFAC through transcutaneous electrodes.

Therefore, the purpose of this experiment is to determine the most effective HFAC stimulation parameters delivered through transcutaneous electrodes to block cutaneous sensation in the human hand. We used von Frey monofilaments to test the Mechanical Detection Threshold (MDT) of healthy controls before, during, and after electrical stimulation. We hypothesized that HFAC would increase the MDT in healthy controls by at least 10 times their baseline MDT and reduce their sensation to a Loss of Protective Sensation. We also further hypothesized that this induced sensory nerve block would not significantly reduce pinch grip strength during stimulation. We decided to test across a range of HFAC stimulating frequencies to determine the robustness of HFAC electrical sensory nerve blocks.

## METHODS

### Study Population

We recruited 21 healthy adults to be a part of this IRB-approved study (University of Pennsylvania – Protocol #851364). Before participation, we confirmed that each participant did not have any neurological conditions like epilepsy or any implanted medical devices like pacemakers that could be impacted by electrical stimulation. We chose to only stimulate one limb for each subject for feasibility reasons, so subjects were allowed to choose which of their limbs was stimulated.

### Quantitative Sensory Testing

Before applying electrodes, we measured baseline Mechanical Detection Threshold (MDT) of the thenar eminence and palmar surface using von Frey monofilaments. Subjects were asked to close their eyes and verbally report if they detected a touch from the monofilament. We applied each monofilament to the skin in 7 randomized positions on the palmar surface and thenar eminence as well as a single position on the carpal tunnel and a single position of the forearm as control locations. If a subject was able to correctly identify 4 out of the 7 touches without more than 2 false positives, they were considered to have detected the monofilament, and we moved on to the next lowest monofilament force level. We repeated this protocol until the subject was no longer able to detect the monofilament or, in the case of one patient, there were no lighter monofilaments to test. We repeated this process in the opposite direction (increasing monofilament force level) when electrical stimulation was applied to determine how much MDT had increased during nerve block. Von Frey monofilaments are reported in grams and arranged into 4 logarithmic force categories, each spaced in linear force increments: Normal (0.0045-0.0677g), Diminished Light Touch (0.1660-0.4082g), Diminished Protective Sensation (0.6958-2.052g), and Loss of Protective Sensation (3.632-477.0g). Clinically, a 10g monofilament is the threshold filament used to screen for diabetic neuropathy of the plantar surface of the foot and the big toe. (32–34) The hand and face are the most sensate parts of the body, so smaller increases in MDT are considered a Loss of Protective Sensation. Historically, a threshold of 0.4g has been established as sensitive to the onset of peripheral neuropathy in the hand which corresponds to a 10-fold increase in MDT. (35,36)

### Grip Strength

We used a key pinch grip strength test with a pinch gauge (NC70141, North Coast Medical, USA) to understand how our HFAC frequencies impacted motor function. Subjects were asked to place their forearm on a table with their elbow in neutral pronosupination. The pinch gauge was placed on the second finger supporting the weight of the gauge and the thumb pinched down. Subjects were instructed to pinch as hard as they could and were given verbal encouragement while pinching. They repeated the pinch 3 times and the average of the 3 pinches was recorded.

### Electrical Stimulation

The skin on the radial side of the volar aspect of the wrist 3-5 cm proximal to the crease of the wrist was first lightly abraded and then cleaned with isopropyl alcohol. Two pre-gelled hydrogel electrodes (1 cm^2^) were applied to either side of the tract of the median nerve over the prepped skin. We kept the orientation of the anode and cathode with respect to the nerve trunk constant across all subjects, with the anode on the radial side of the forearm and the cathode on the ulnar side (**Figure 1**). The electrodes were placed 1 cm apart from one another centered over the median nerve. We attached the electrodes to a constant current stimulator (Digitimer, DS8R, UK) capable of delivering pulse trains of up to 10 kHz in frequency. We triggered the constant current stimulator with a custom-built pulse generator using a microcontroller with a 16 MHz clock (ATmega328P, Arduino Uno Rev3, Partiva, Italy) designed to deliver pulse trains in the kilohertz frequency range in increments of 1 kHz. Each subject was stimulated using a 3, 5, 8, and 10 kHz symmetric, biphasic square wave pulse train with the maximum allowable pulse width for each frequency based on the stimulator’s capabilities per frequency (**Table 1**). The stimulation amplitude was proportional to the stimulation frequency, with faster stimulations delivering a greater current (**Figure 2**). These alternating current stimulations had a duty cycle ratio of 1:1, meaning that higher stimulation frequencies were paired with shorter stimulation bursts. It is important to note that the total signed charge is 0, meaning that this study used charge neutral stimulation to ensure nerve safety.

**Table 1.** Stimulation parameters used during each stimulation.

| **Frequency (kHz)** | **Pulse Width (µs)** | **Mean Charge per Pulse (µC)** |
|---|---|---|
| 3 | 80 | 1271 |
| 5 | 50 | 1247 |
| 8 | 30 | 1225 |
| 10 | 20 | 890 |

**Figure 1.**
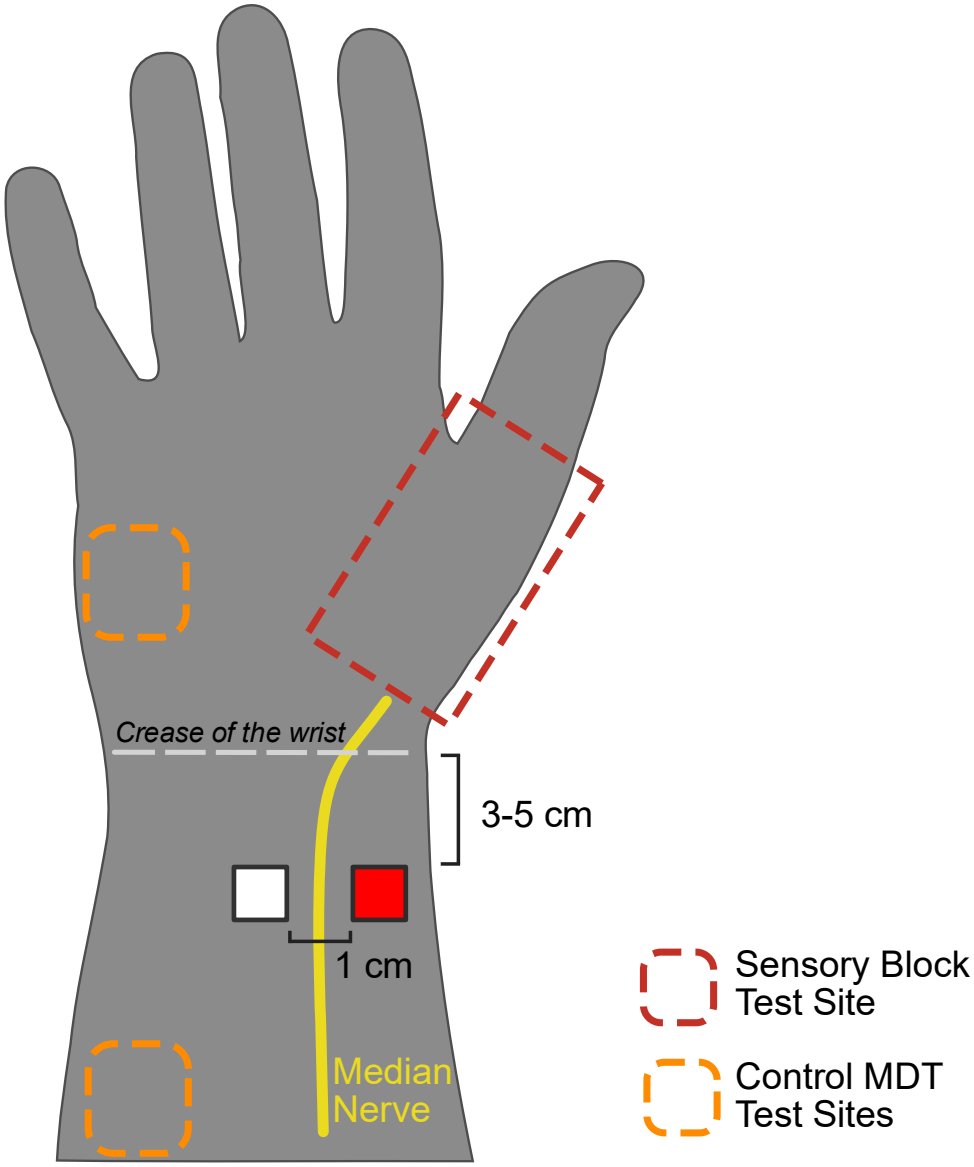
We placed the electrodes (red and white squares) 1 cm apart from one another on the ulnar and radial side of the median nerve tract (yellow line) 3-5cm distal to the crease of the wrist depending on the stature of the participant. During stimulation, we used monofilaments to test the sensation of thenar eminence and thumb (dashed red box). To ensure that participants were able to detect each monofilament in non-targeted areas, we also tested in 2 control areas that were not affected by the electrical nerve block, depicted as dashed orange boxes.

**Figure 2.**
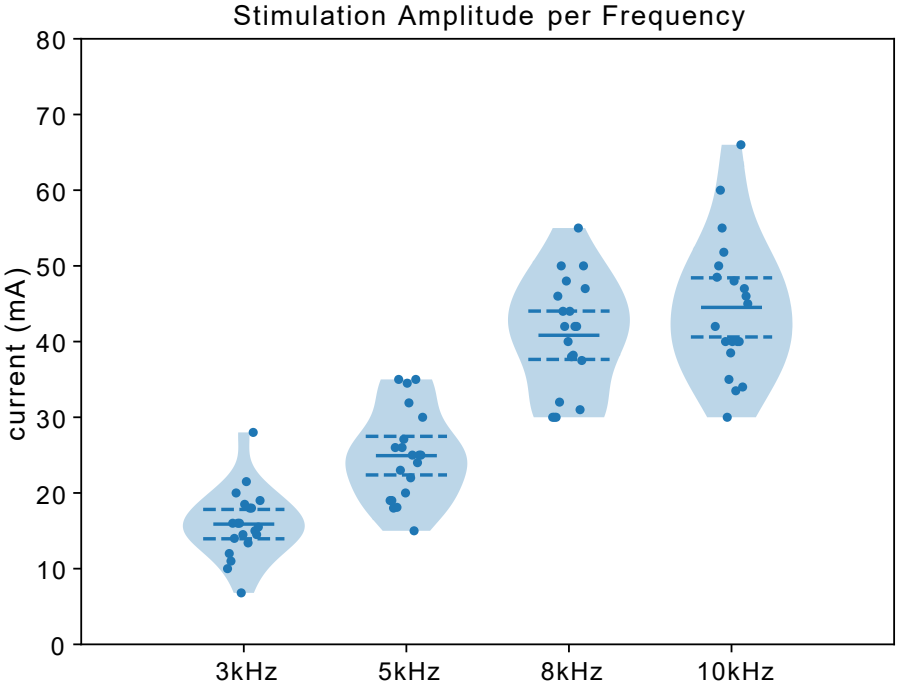
Stimulation amplitudes tolerated by each participant during each of the four tested stimulation frequencies. Each participant is represented by a blue dot, the mean amplitude is represented by a solid blue line, and the 95% confidence intervals are represented by dashed blue lines.

The order of frequencies was randomized for each subject, and subjects were blinded to the stimulation frequency. For each stimulation frequency, we started at 0 mA and steadily increased the current amplitude until the subject reported that the sensation was as strong as tolerable without being uncomfortable or until the first, second, or third fingers involuntarily contracted. To reduce the chances of spinal cord adaptation during stimulation, we tried to minimize the amount of time each subject was exposed to stimulation by quickly increasing the current amplitude and minimizing the amount of time between monofilament tests. The average time to complete the sensory testing and grip strength battery for each stimulation frequency was 4 minutes and 30 seconds, and subjects were given 2-5 minutes of rest between each stimulation session.

### Statistical Analysis

We compared MDT and grip strength in our healthy control group across stimulation conditions using one-way repeated measures ANOVA and post-hoc Tukey tests to determine which stimulation frequencies were most effective at reducing sensation and how those parameters impacted motor function. We tested our data for sphericity using the Mauchly and JNS test and found that the MDT data violated sphericity (W = 0.045, *p* < 0.0001) so we used the Greenhouse-Geisser corrected statistics for those ANOVA results. Grip strength did not violate the sphericity assumption, so we did not correct these data. We tested our central hypothesis that HFAC stimulation would reduce cutaneous sensation without reducing grip strength against the null at a significance level of α = 0.05. To account for the logarithmic scale of the von Frey filaments, we log transformed the monofilament forces before fitting the ANOVA. We report F-values and associated p-values for each ANOVA comparison as well as the post-hoc p-values calculated from the Tukey tests for each individual comparison group.

## RESULTS

All subjects had normal cutaneous sensation before starting stimulation and their key grip pinch strength was within or above normative values for their ages (**Table 2**). (35,37) All tested frequencies significantly reduced cutaneous sensation by at least 5.3g (F = 203.59, *p* < 0.0001, **Figure 3**). The 5kHz frequency had the largest mean difference in monofilament force with the baseline (mean difference = 5.67g, p < 0.0001) but all the stimulation frequencies we tested significantly increased MDT compared to baseline (p < 0.0001) and did not differ with one another (p >= 0.973). Additionally, during stimulation, all subjects were able to detect the monofilaments in the control testing locations on the ulnar side of the palm and the volar aspect of the forearm proximal to the stimulation site. Key pinch grip strength was diminished across all stimulation conditions (F = 2.76, *p* = 0.023, **Figure 4**). Tukey tests revealed that grip strength was 5% lower during stimulation than during the pre and post testing (mean difference = 1.125 kgs) but was the same across all stimulation frequencies (p >= 0.926).

**Table 2.** Demographic information of study participants.

|  | **Males** | **Females** |
|---|---|---|
| **Count** | 9 | 12 |
| **Age (years)** | 23 ± 0.6 | 23 ± 0.5 |
| **Height (cm)** | 184 ± 6 | 162 ± 5 |
| **Weight (kg)** | 79 ± 11 | 59 ± 8 |

**Figure 3.**
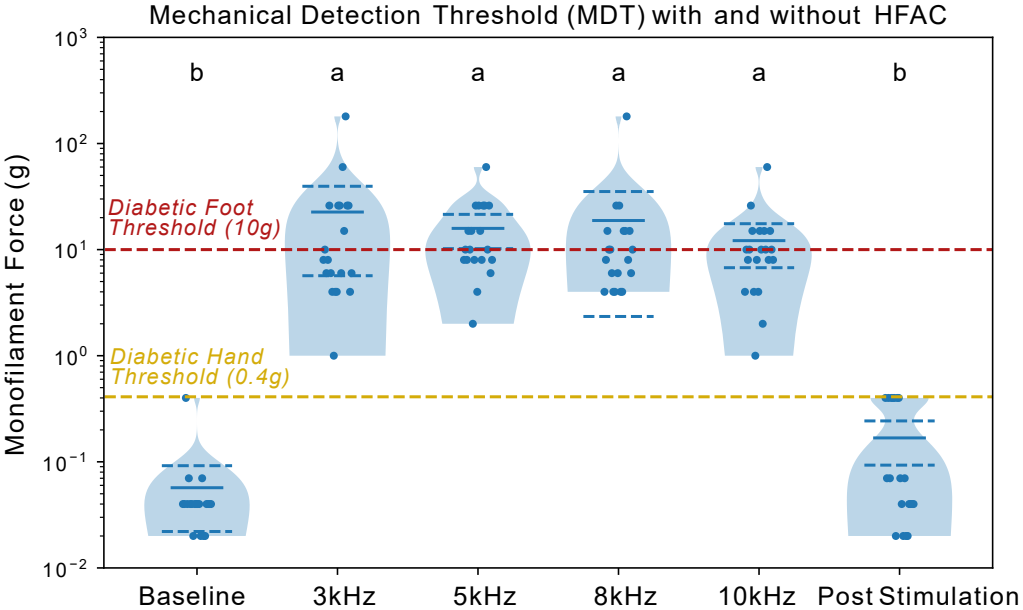
Mechanical Detection Threshold (MDT) increases during each of the four tested stimulation frequencies and returns to baseline values when HFAC is stopped. Each participant is represented by a blue dot, the mean amplitude is represented by a solid blue line, and the 95% confidence intervals are represented by dashed blue lines. For comparison, we also included the clinical thresholds used for Diabetic Neuropathy of Hand (0.4g) as a dashed yellow line, and Diabetic Neuropathy of the Foot (10g) as a dashed red line. Statistically significant differences (p < 0.0001) are noted using Compact Letter Display.

**Figure 4.**
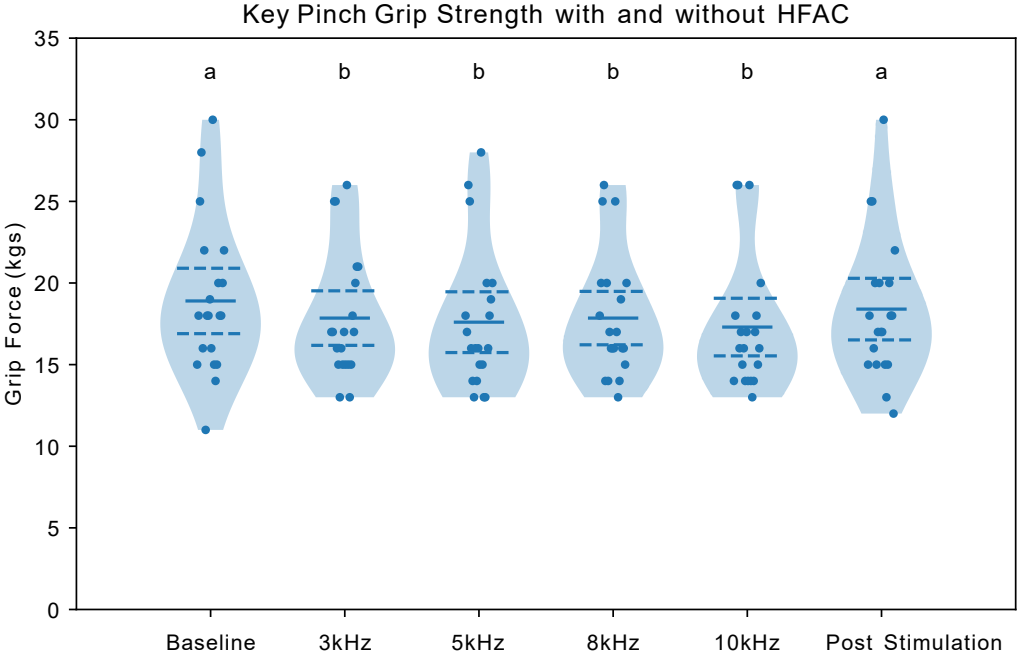
Key pinch grip strength was diminished by ∼5% during each of the four tested stimulation frequencies and returned to normal after stimulation. Each participant is represented by a blue dot, the mean amplitude is represented by a solid blue line, and the 95% confidence intervals are represented by dashed blue lines. Statistically significant differences (p < 0.024) are noted using Compact Letter Display.

## DISCUSSION

We demonstrated that it is possible to reduce cutaneous sensation using HFAC electrical stimulation in healthy controls using a range of kilohertz frequencies. Key pinch grip strength was also diminished, but the decrease was small and likely due to a loss of proprioception and strong paresthesia induced by the maximum tolerable stimulation intensity. Importantly, we were able to increase Mechanical Detection Threshold by a minimum of 5.3g across all stimulation frequencies compared to a mean increase of 0.75g from pre- to post-stimulation, supporting our claim that we are inducing an electrical nerve block rather than causing spinal cord adaptation. The increase in MDT during stimulation was 177 times greater than pre-stimulation, 32 times post-stimulation, and 13 times greater than the threshold for diabetic neuropathy of the hand, confirming our hypothesis that an electrical nerve block using HFAC could increase MDT by at least 10-fold.

Our findings using our new HFAC paradigm build on and improve upon the work done by Avendaño-Coy et al. and Serrano-Muñoz et al in a few important ways. First, our experimental design reduces each person’s time under stimulation meaning that any changes in cutaneous sensation are more likely the result of an electrical nerve block rather than a gate-control modulated spinal cord adaptation. More importantly, the ability to induce a nerve block immediately after reaching peak stimulation intensity rather than needing to wait for 15-20 minutes for the spinal cord to adapt makes this stimulation paradigm much more feasible as a clinical tool. Second, the small reduction in grip strength during stimulation suggests that HFAC could be used during physical therapy without interfering in joint function. One of the primary challenges to overcome for patients in physical therapy is the ability to fully engage in the exercises that are meant to improve their recovery. Pain from allodynia and hyperalgesia can limit function and discourage patients from participating in physical therapy, (38) and tools that can temporarily reduce pain non-invasively have the potential to improve outcomes. Finally, our HFAC paradigm being effective across a wide range of kilohertz frequencies means that it can be readily adapted for use in other body locations. The wrist is an excellent stimulation target, as the small amount of tissue between the stimulating electrodes and the nerve means that relatively small amounts of energy are needed to block sensory nerve conduction while preserving motor function. Stimulating at frequencies as high as 10kHz requires pulse widths that are very short and the energy per pulse is quite low, limiting the depth the electric current can penetrate tissue. In joints like the knee, lower frequencies and longer pulse widths will be necessary to get through the thicker tissue.

Our study had several limitations to consider when interpreting our results. First, we did not implement any placebo control for our stimulation paradigm. While HFAC nerve blocks have been demonstrated many times, it is still possible that the increases in MDT we saw in our healthy controls are due to placebo. We attempted to avoid patient guessing by randomizing the order of the monofilament testing locations and the time between monofilament depressions. Additionally, comparable work is usually designed to be double blinded while we only blinded our subjects to the stimulation conditions. Future work will need to include double-blinded, sham-controlled designs to ensure that the effects we observe are truly the result of a nerve block. Second, our study population was much younger than the typical patient that we would eventually target as the primary recipient of HFAC as a therapeutic. Age is known to decrease cutaneous sensation (39) and grip strength, (37) and it is possible that older healthy people would be less responsive to electrical stimulation than our controls were. However, the effects we saw on healthy young adults were so large that it is unlikely that age alone would be enough to reduce the effectiveness of the block. We let subjects choose which limb they wanted to be stimulated. While there is no known difference between dominant and non-dominant limbs in terms of MDT, grip strength is known to be lower in the non-dominant limb. Only 2 subjects chose to use their dominant limb for testing, so we were unable to determine if there was a statistically significant effect on nerve block parameters. Finally, while we randomized the order of our stimulation frequencies and tried to minimize the amount of time that subjects were stimulated, it is likely that gate control effects were present at the end of each study session. While the post-stimulation MDT did not significantly differ from the pre-stimulation MDT for the whole population, MDT was increased by a mean of 0.75g across all subjects. Using transcutaneous stimulation depolarizes the cutaneous afferent nociceptors over the target nerve trunk which originate more proximally than the location of the induced nerve block. As a result, any duration of stimulation will send sensory signals to the spinal cord and eventually drive gate control adaptation. However, we are confident that the increases in MDT we observed in this study are the result of an electrical nerve block because they are achievable immediately after reaching the peak tolerable stimulation amplitude rather than 15 to 20 minutes after beginning stimulation. Additionally, the strong paresthesia patients report during stimulation is felt distal to the nerve block in the first, second and third fingers which corresponds to the median nerve innervation pattern.

In conclusion, we have demonstrated that electrical nerve blocks using HFAC are an effective, non-invasive way to reduce sensation in healthy controls, and is a clinically viable option to manage pain and function for CMC OA patients. Modifying the function of the peripheral nervous system and bypassing the modulatory role of the spinal cord in patients with chronic pain offers an exciting opportunity to both study the mechanisms of chronic pain and develop new therapeutic tools to non-surgically improve patient outcomes. Blocking sensation and pain during therapeutic exercises could be used for neuromodulation to retrain the brain and overcome deleterious changes to the central nervous system that result from long term exposure to the noxious stimulus brought on by degenerative conditions like OA. Future work will focus on increasing the usability of HFAC as well as determining the stimulation parameters that will make it possible to stimulate nerves around other frequently injured joints like the hip and knee.

## Data Availability

All data produced in the present study are available upon reasonable request to the authors.

## Author Contributions

TJH, QT, and JRB conceived and designed research, TJH analyzed the data, TJH and RT performed experiments, TJH and JRB interpreted results of experiments, TJH prepared figures, TJH drafted manuscript, all authors edited and revised manuscript, all authors approved final version.

## Funding Acknowledgements

This work was supported by NIH/NIAMS T32AR007132 and P50AR080581 and Department of Veterans Affairs I50RX004845.

